# Results of an open-label, single-arm, phase I study evaluating the safety, tolerability, and pharmacokinetics of topical TCP-25 in patients with hard-to-heal leg ulcers

**DOI:** 10.64898/2026.12.11.26370231

**Authors:** Karl Wallblom, Sigrid Eriksson, Katarina Lundqvist, Matilda Hugerth, Anna-Karin Lindqvist, Artur Schmidtchen

## Abstract

There is an unmet need for wound treatments that address excessive inflammation and bacteria in hard-to-heal wounds. TCP-25, a thrombin-derived C-terminal peptide with anti-inflammatory and antimicrobial activity, offers a new therapeutic approach. We conducted an open-label, single-arm, ascending-dose study (clinicaltrials.gov registration NCT05378997) to evaluate the safety, tolerability, and pharmacokinetics of topical TCP-25 gel in 6 patients ≥40 years old with venous insufficiency and hard-to-heal leg ulcers. Participants received TCP-25 gel four times weekly: 2.9 mg/mL for two weeks, then 8.6 mg/mL for one week. All participants completed the study. Three participants reported seven adverse events (2 mild and 5 moderate), all assessed as unlikely to be related to TCP-25 gel treatment. No clinically significant changes were observed in electrocardiograms, vital signs, or mean laboratory parameters. No plasma concentrations of TCP-25 above the lower limit of quantification (90 nmol/L) were quantifiable. Exploratory assessments (n = 5) showed a mean increase in wound area during the standard care run-in (+0.12 cm²/day, SD 0.28) and a decrease in all participants during TCP-25 treatment (mean -0.14 cm²/day, SD 0.13; mean reduction 45.1%, SD 33.2). In conclusion, TCP-25 gel was safe and well-tolerated during repeated dosing over 3 weeks in patients with hard-to-heal leg ulcers.

**Significance:** Hard-to-heal wounds impair quality of life and often persist despite standard care, highlighting the need for new treatments. TCP-25 is a peptide with antimicrobial and anti-inflammatory activity demonstrated in laboratory and animal studies. In six patients with hard-to-heal leg ulcers, TCP-25 gel was well tolerated after repeated application over three weeks. No serious adverse events or abnormal local reactions were reported, and all adverse events were mild or moderate and assessed as unlikely to be related to treatment. These findings support continued clinical development of TCP-25 gel as a potential wound treatment.

## 1 Introduction

Hard-to-heal wounds affect millions of patients worldwide, particularly older adults and people with comorbidities such as obesity, vascular disease, or diabetes (1). Beyond their impact on quality of life, these wounds pose a serious infection risk and can, in severe cases, progress to sepsis or require amputation (1,2). Despite advances in wound care, many wounds still fail to heal with standard care (2,3).

Venous leg ulcers have an annual prevalence of approximately 1.5% among adults aged 65 years or older (4) and arise from chronic venous insufficiency, resulting in sustained venous hypertension, impaired microcirculation, and progressive tissue damage (5,6). These ulcers often show dysregulated inflammation with elevated pro-inflammatory cytokines such as IL-1β, IL-6, IL-8, and TNF-α and increased protease activity, which has been associated with poor healing (6,7). They are frequently colonized by multiple bacterial species, including *Staphylococcus aureus* and *Pseudomonas aeruginosa* (8), and may harbor biofilms (9,10). Bacterial components, including lipopolysaccharide (LPS) from Gram-negative bacteria, can activate Toll-like receptors and contribute to sustained local inflammation (11,12).

Current management of hard-to-heal wounds relies primarily on optimizing the wound environment through dressings and debridement while managing underlying conditions such as diabetes and venous insufficiency (13). Beyond systemic antibiotics when clinically indicated, local antimicrobial strategies include antiseptic solutions and antimicrobial dressings containing agents such as silver and polyhexamethylene biguanide (PHMB) (14). However, high-quality evidence of improved healing remains limited for many commonly used local antimicrobial treatments (15,16). For example, silver-containing dressings have not demonstrated a consistent benefit on complete healing of venous leg ulcers (6,16), and preclinical studies have raised concerns about potential cytotoxicity (17). Similarly, clinical evidence for PHMB in wound care is also limited and inconsistent (15,18,19). The coexistence of bacterial burden and persistent inflammation in hard-to-heal wounds provides a rationale for treatments that address both processes (20,21).

Thrombin-derived C-terminal peptides (TCPs) are endogenous antimicrobial and anti-inflammatory peptides naturally present in human wounds (21–23). TCP-25 is a synthetic peptide consisting of 25 amino acids (GKYGFYTHVFRLKKWIQKVIDQFGE; 3,088.6 Da) that corresponds to the C-terminal sequence of human thrombin. It includes multiple naturally occurring TCP sequences and can be cleaved into biologically active fragments similar to those generated in wounds (21). Experimental studies have identified two complementary modes of action relevant to wound applications. First, TCP-25 exerts anti-inflammatory effects by neutralizing LPS and binding to the LPS-binding pocket of CD14, thereby reducing inflammatory signaling through Toll-like receptor 4 (24–27). It also attenuates inflammatory responses to other microbial products, such as lipoteichoic acid, peptidoglycan, and zymosan (24,28), and reduces neutrophil activation and migration (29). Second, it exerts direct antimicrobial effects through bacterial membrane disruption and is active *in vitro* against *S. aureus*, *P. aeruginosa*, and multidrug-resistant strains (21,22). In murine and porcine infection models, topical TCP-25 gel reduced bacterial load and local inflammation and improved wound healing (21,30), supporting its clinical investigation in hard-to-heal wounds such as venous leg ulcers.

The safety and tolerability of TCP-25 gel were recently evaluated in a first-in-human study, Part 1 of this three-part Phase 1 clinical trial (NCT05378997), where ascending doses (0.86, 2.9, and 8.6 mg/mL) were applied to standardized epidermal suction blister wounds in 24 healthy volunteers (31). This study identified no TCP-25-related safety or local tolerability concerns and no quantifiable systemic exposure, supporting progression to the present study.

The present study (Part 2) was designed primarily to evaluate the safety and tolerability of repeated topical applications of TCP-25 gel in patients with hard-to-heal leg ulcers and documented venous insufficiency. The secondary objective was to assess potential systemic exposure. The exploratory objective included evaluating wound healing by measuring the open wound area.

## 2 Materials and Methods

The CONSORT reporting guidelines and checklist were used to prepare this manuscript (32). As this study was not randomized, checklist items that were not applicable were omitted. This study was designed as an open-label, single-arm, ascending-dose study to evaluate the safety, tolerability, and systemic exposure of multiple administrations of topical TCP-25 at two dose levels. This trial represented Part 2 of a three-part Phase I study (NCT05378997), with the aim of progressing to the vulnerable dystrophic epidermolysis bullosa population in the final part. There was no patient or public involvement in the design, conduct and reporting of the trial.

### 2.1 Participants and setting

The planned sample size was 6 participants. No formal sample size calculation was performed because the study was primarily designed to assess safety and tolerability.

The study took place at the Clinical Trial Unit of Skåne University Hospital (Lund, Sweden). Patients were recruited from the dermatology clinic at Skåne University Hospital, Lund, Sweden. Eligible participants were male and female patients of non-childbearing potential, aged ≥40 years, with documented venous insufficiency and a systolic index >0.6. Target ulcers had to be present for more than 6 weeks and the target ulcer area applicable for treatment had to be ≤30 cm², as measured with the Silhouette camera system, comprising no more than 2 separate ulcers. Key exclusion criteria included clinical signs of infection requiring antibiotic treatment, albumin <25 g/L or capillary Hb <90 g/L, HbA1c >70 mmol/mol, and recent use of systemic corticosteroids, immunosuppressants, or antibiotics within 2 weeks prior to screening. Full inclusion and exclusion criteria are provided in the Supplementary Material. Participants could withdraw voluntarily at any time or be discontinued by the investigator for significant adverse events, severe protocol non-compliance, loss to follow-up, or prohibited medication use, as further described in the Supplementary Material. A physical examination, including assessments of general condition, lymph nodes, throat, heart, lungs, and abdomen, was done at the screening visit.

Demographic information, baseline characteristics, medical/surgical histories, and concomitant medications were documented in electronic case report forms and coded using MedDRA (v24.1) and the WHO Drug Dictionary (2021).

### 2.2 Intervention and treatment administration

TCP-25 gel was formulated as a proprietary hydrogel based on hydroxyethyl cellulose, containing glycerol for isotonicity at pH 7.0. The TCP-25 gel was manufactured under good manufacturing practices as a sterile investigational medicinal product by a licensed contract manufacturer and was supplied by Xinnate AB, which holds all patents. TCP-25 gel was administered at 2 strengths: 2.9 mg/mL and 8.6 mg/mL.

The study comprised four sequential one-week periods: (1) run-in period with standard care only, (2–3) treatment periods 1 and 2 (TCP-25 2.9 mg/mL, 0.1 mL/cm², administered 4 times weekly), and (4) treatment period 3 (TCP-25 8.6 mg/mL, 0.1 mL/cm², administered 4 times weekly). Each participant received a total of 12 TCP-25 applications over the 3-week treatment period. The complete treatment and assessment schedule is shown in Figure 1.

**Figure 1.**
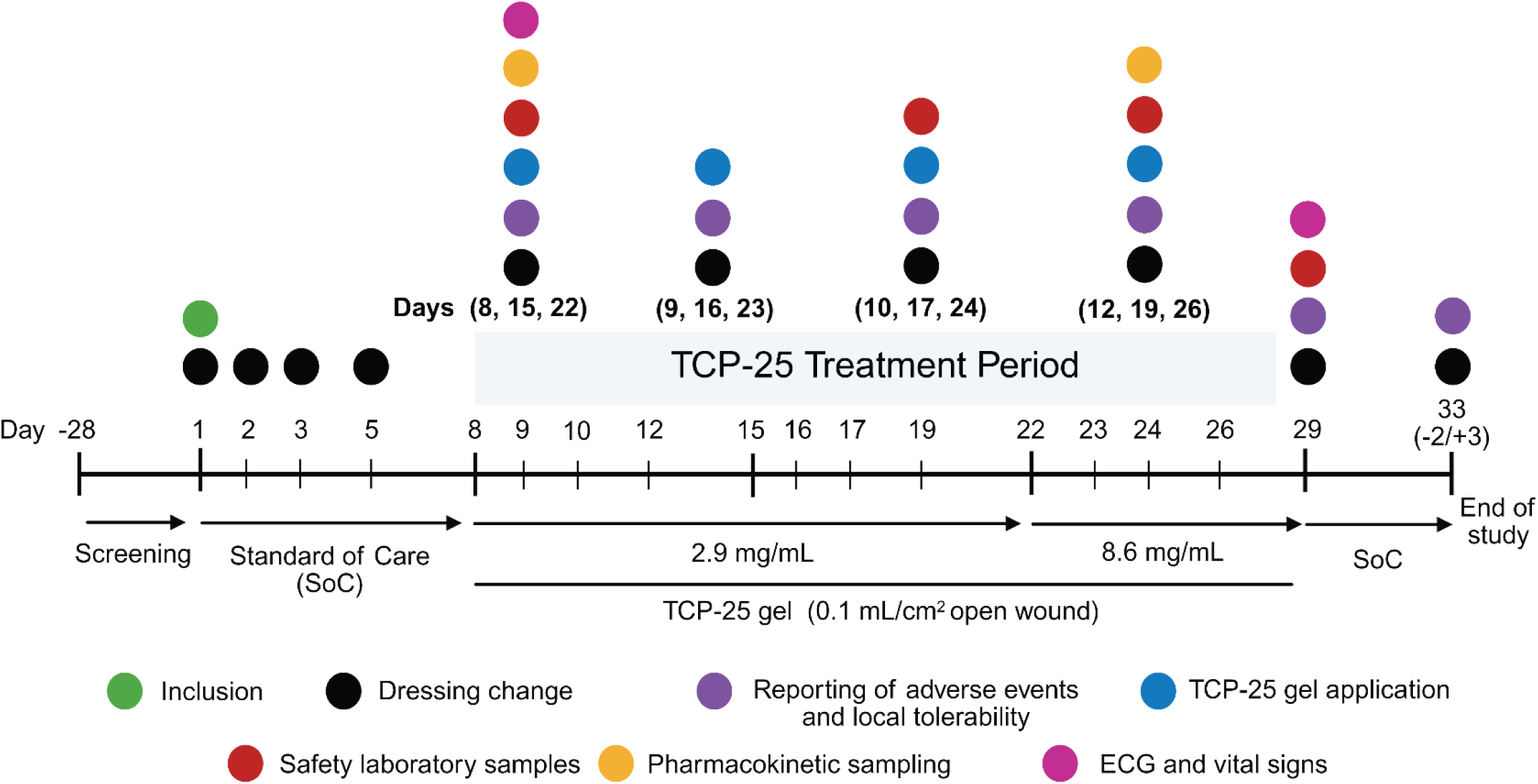
Schedule of treatment and assessments. After a 1-week run-in period with standard of care treatment, participants received TCP-25 gel (0.1 mL/cm²) 4 times weekly at 2.9 mg/mL in Treatment Period 1 (Days 8–12) and Treatment Period 2 (Days 15–19), followed by 8.6 mg/mL in Treatment Period 3 (Days 22–26), giving 12 doses in total. Once the first 2 participants completed Treatment Period 1, the internal safety review committee reviewed the safety, tolerability, and PK data before dosing of these participants could commence in Treatment Period 2 and before Treatment Period 1 could be initiated for the 4 remaining participants. Figure created using BioRender.

Dose levels were selected based on effective concentrations identified *in vitro* and *in vivo*, (21,33) and safety findings from Part 1 of this clinical trial (31).

All applications were performed by trained study personnel under medical supervision to ensure compliance and safety. TCP-25 gel was applied to the entire wound surface, immediately followed by application of a polyurethane wound dressing (Mepilex, Mölnlycke Healthcare, Gothenburg, Sweden) overlapping the wound area by 0.5-2 cm as the primary dressing.

Standard wound care was maintained throughout the study, as per the participating clinic’s routines and national recommendations. At each visit, old dressings were removed and wounds were cleaned gently with soap and water. Crusts were removed from wound and periwound areas, and when debridement was clinically indicated, lidocaine gel was applied to the wound for 5-15 minutes followed by mild mechanical debridement using Debrisoft lolly (Lohmann & Rauscher, Neuwied, Germany). Additional instruments (scissors, tweezers, or curettes) were used as clinically mandated. Cavilon (3M, Saint Paul, USA) was applied to wound edges prior to dressing application. Primary dressings were covered with sufficiently large absorbent outer dressings (DryMax, Absorbest, Kisa, Sweden) that overlapped the primary dressing. Additional protective gauze was applied as needed, following clinical routine. Standard compression therapy (Coban 2-layer, 3M, Saint Paul, USA) was applied according to clinical protocols. Application of antiseptic solutions to target wounds, including potassium permanganate, polyhexanide, acetic acid, and other antiseptics, was avoided during the study period. Antiseptics could be used on non-target wounds if clinically mandated. During the run-in period (Week 1), participants received standard wound care alone.

Concomitant medications were permitted based on the investigator’s clinical judgment. These included topical corticosteroids for the skin surrounding the target wound (provided the wound dressings remained intact), systemic antibiotics to treat infections, and medications at stable doses for pre-existing medical conditions (including insulin for stable diabetes). Other medications could be administered if the investigator considered them necessary for participant safety and well-being. In such cases, the investigator assessed continued study participation on a case-by-case basis.

An internal safety review committee (iSRC) comprising the principal investigator, co-investigator, clinical research manager, and pharmacokineticist reviewed safety, tolerability, and pharmacokinetic data after the first two participants completed each treatment period before dose escalation could proceed. Stopping rules followed CTCAE v5.0 guidelines and recommendations by Sibille et al (34). The detailed dose escalation and stopping criteria are provided in Supplementary Table 1.

### 2.3 Primary endpoints

The primary endpoints were safety and tolerability, assessed by the frequency, severity, and seriousness of adverse events (AEs), local tolerability, and clinically significant changes from baseline in 12-lead ECG parameters, vital signs, laboratory parameters (clinical chemistry, hematology, and coagulation), and physical examinations. Assessments followed the schedule in Figure 1.

Local tolerability was assessed by direct wound inspection for abnormal reactions compared to expected wound healing, including periwound and wound erythema, edema and swelling, necrosis, crusting, and hemorrhage. Abnormal reactions were to be recorded in a local tolerability event log.

AEs, including serious adverse events (SAEs), were recorded at each study visit from the first gel application to the end-of-study visit, based on spontaneous reports, clinical observation, or nonleading questions. All AEs were classified and graded according to CTCAE v5.0 (severity grades 1-5) and assessed by the investigator as unlikely, possibly, or probably related to treatment. Detailed assessment procedures, AE reporting criteria, and causality definitions are provided in the Supplementary Material.

### 2.4 Secondary endpoints

The secondary endpoint was to evaluate systemic exposure to TCP-25 following topical application. Venous blood samples (approximately 5 mL) were collected at time points indicated in Figure 1. Plasma TCP-25 concentrations were measured predose and at 0.5, 1, and 3 hours post-application.

Plasma samples were processed by centrifugation, divided into two aliquots in polypropylene cryotubes, and frozen at <-70°C within 1 hour. Analysis was performed by Q&Q Laboratories AB (Göteborg, Sweden) using a validated liquid chromatography-tandem mass spectrometry method with a lower limit of quantification of 90 nmol/L.

### 2.5 Exploratory endpoints

The exploratory endpoint was to evaluate wound healing at visits and from photographs by the investigators. To measure open wound area, the target wounds were photographed after removal of the dressing, using a SilhouetteStar wound camera system (Silhouette, Aranz Medical, Christchurch, New Zealand) at all study visits. The wounds were photographed after being cleaned but prior to the application of TCP-25 gel. At least 2 images were taken of each wound. The open wound area was then calculated by the investigators tracing the wound edges using the Silhouette Connect program (version 4.14).

### 2.6 Statistics

Continuous data are presented as mean, standard deviation (SD), median, and range (minimum-maximum). Categorical data are presented as counts and percentages. Descriptive analyses were performed using SAS version 9.4 or later (SAS Institute, Cary, NC, USA). Baseline was defined as the last assessment before initial TCP-25 administration. Outliers were retained in analyses. Missing data were not imputed, except that laboratory values outside detection limits were set to the limit value. Planned pharmacokinetic analyses could not be performed because all plasma TCP-25 concentrations were below the lower limit of quantification.

The full analysis set (all six enrolled participants) was used for primary and secondary endpoints. The exploratory analysis population (n = 5) excluded participant 6, whose baseline wound area exceeded 30 cm². Per the protocol, this participant received treatment applied to a fixed 30 cm² area, which shifted location as wound borders changed, precluding direct comparison of wound size measurements with other participants.

Because the study period was short, wound healing was assessed as change in wound area rather than complete closure, in line with alternative endpoints discussed by Bull et al. (35) and Verma et al. (36). For participants with two target wounds, the summed area was used. Change in wound area (cm²) was calculated as the area at the end of a period minus the area at its start, and relative change (%) as this difference divided by the starting area, multiplied by 100. Negative values indicate a decrease in wound area. Change in wound area was calculated for the run-in (Days 1-8), the 2.9 mg/mL period (Days 8-22), the 8.6 mg/mL period (Days 22-29), the total TCP-25 treatment period (Days 8-29), and follow-up (Days 29-33). Daily rates of change were estimated as described by Bull et al. (35). For each period, a straight line was fitted to wound area against study day by linear regression, and its slope gave the change rate (cm²/day). The relative change rate (%/day) was obtained in the same way after expressing each area as a percentage of the area at the start of the period. Because of the exploratory design and small sample size (n = 5), no formal hypothesis testing was performed for wound healing endpoints.

## 3 Results

### 3.1 Participant flow

A total of 9 patients with hard-to-heal leg ulcers were screened. Three patients were screening failures due to meeting the exclusion criteria: 2 due to “albumin <25 g/L or capillary Hb <90 g/L, or HbA1c > 70 mmol/mol at the time of the screening visit” and 1 due to “investigator considered the patient unlikely to comply with study procedures, restrictions and requirements.” Ultimately, 6 patients were included in the study (Figure 2). The first patient was screened on January 26, 2023, the first participant was included on February 6, 2023, and the last participant’s last visit occurred on April 5, 2023. All 6 participants completed the study and received all 12 applications of TCP-25 as planned. No major protocol deviations were recorded during the study.

**Figure 2.**
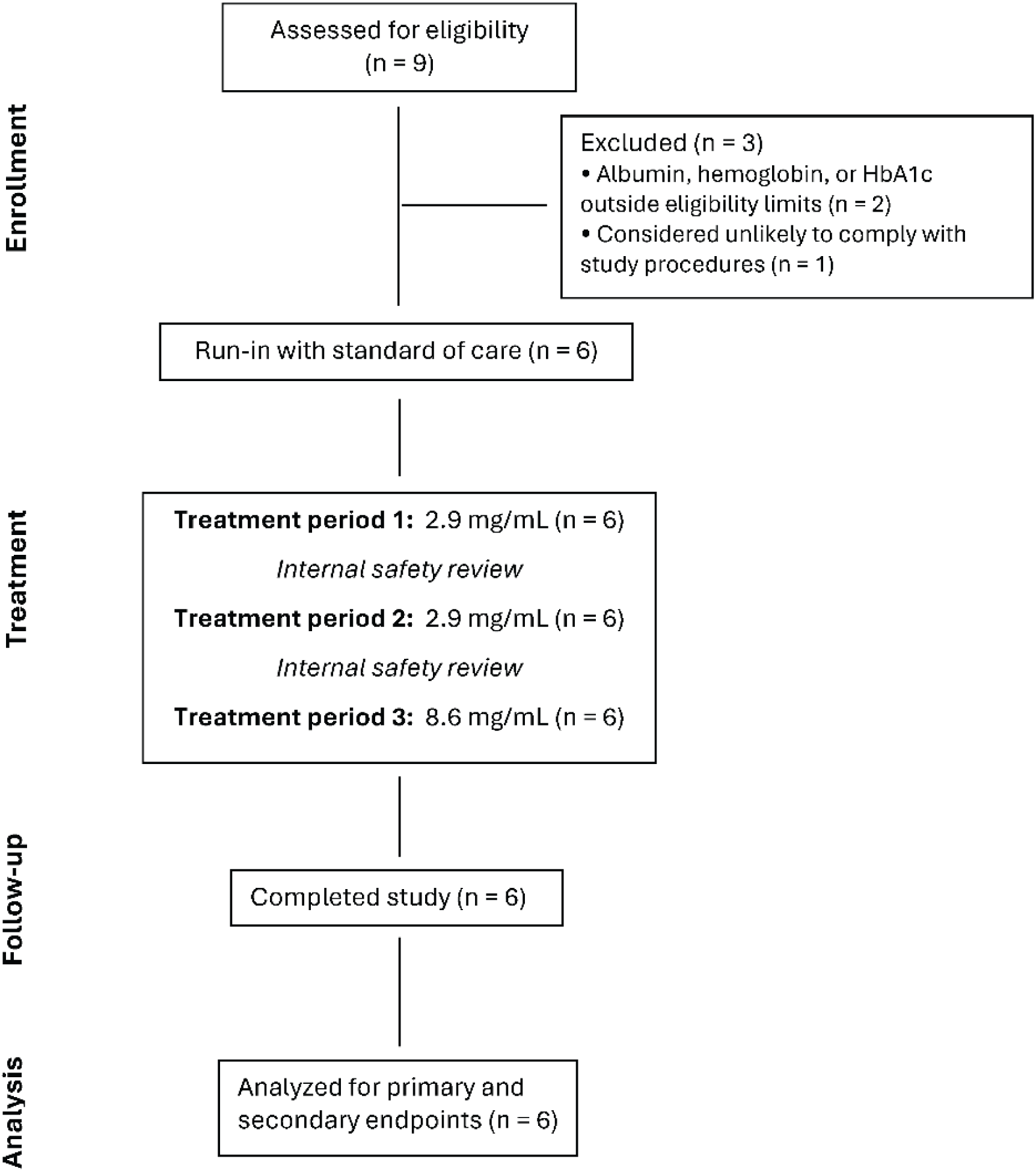
Participant flow diagram. An internal safety review committee reviewed the safety, tolerability, and pharmacokinetic data prior to progression to the next treatment period. All participants completed the study.

### 3.2 Participant baseline characteristics and demographics

The 6 participants in the study comprised 2 females and 4 males with a median age of 78.0 years (range 70–93 years). All participants had documented venous insufficiency, as required by the inclusion criteria. Relevant medical history included deep vein thrombosis (n = 3), peripheral venous disease (n = 2), arterial insufficiency (n = 1), arteriosclerosis (n = 1), hypertension (n = 3), and type 1 (n = 1) or type 2 (n = 1) diabetes mellitus (Table 1). All reported medical history is detailed in Supplementary Table 2. No participant had any abnormal physical examination findings at the screening that were assessed as being clinically significant by the investigator.

**Table 1.** Participant baseline characteristics and relevant medical history.

| **Assessment** | **Value<br>(N = 6)** |
|---|---|
| **Baseline characteristics** |  |
| Age (years); median (range) | 78.0 (70.0–93.0) |
| Height (cm); median (range) | 167.5 (155.0–177.0) |
| Weight (kg); median (range) | 72.0 (64.8–107.8) |
| BMI (kg/m<sup>2</sup>); median (range) | 27.0 (21.8–35.8) |
| Females; n (%) | 2 (33%) |
| Race ”White”; n (%) | 6 (100%) |
| **Relevant medical history; n (%)** |  |
| Skin and wound |  |
| Eczema | 1 (17%) |
| Skin irritation | 2 (33%) |
| Skin ulcer | 6 (100%) |
| Stasis dermatitis | 1 (17%) |
| Skin infection | 1 (17%) |
| Wound complication | 1 (17%) |
| Vascular |  |
| Arterial insufficiency | 1 (17%) |
| Arteriosclerosis | 1 (17%) |
| Deep vein thrombosis | 3 (50%) |
| Hypertension | 3 (50%) |
| Peripheral venous disease | 2 (33%) |
| Diabetes |  |
| Type 1 diabetes mellitus | 1 (17%) |
| Type 2 diabetes mellitus | 1 (17%) |

Medical history terms were coded using MedDRA (v24.1). Selected terms relevant to the study population are shown, grouped by clinical category. The complete medical history by system organ class and preferred term is provided in Supplementary Table 2.

All 6 participants used concomitant medications (Supplementary Table 3). Topical corticosteroids were most common (n = 6), and 4 participants also used a topical corticosteroid–antifungal combination. Other topical treatments for skin and wounds included potassium permanganate (n = 4), zinc bandages (n = 3), and carbamide products (n = 3). Apart from lidocaine gel used for local anesthesia before debridement, target wounds received no topical medication other than the study drug. Other medications included paracetamol (n = 5) and oxycodone (n = 3) for pain. Four participants continued pre-existing antithrombotic therapy throughout the study for current or previous deep vein thrombosis, pulmonary embolism, atrial fibrillation, and arteriosclerosis, respectively. Furosemide was used by 3 participants for current cardiac failure, edema, and peripheral swelling. No prior or concomitant medication was judged to have interfered with endpoint evaluation.

Two of the 6 participants had 2 treated wounds each, and the other 4 had 1 treated wound each. The median area of the treated wounds at baseline (Day 8) was 3 cm^2^ (range 0.7–30 cm^2^). Participant 6 had a wound considerably larger than 30 cm². As permitted by the protocol, a 30 cm² area of this wound was treated, and this treated area is therefore reported instead of the total wound area. The number of treated wounds per participant, the wound area at study start (Day 1) and baseline (Day 8), and the location of each wound are detailed in Table 2.

**Table 2:** Treated wound characteristics.

| **Participant** | **Time since first leg ulcer diagnosis (years)**<sup>†</sup> | **Wound** | **Wound area (cm<sup>2</sup>) at inclusion (Day 1)** | **Wound area (cm<sup>2</sup>) at baseline (Day 8)** | **Wound location** |
|---|---|---|---|---|---|
| 1 | >10 | 1 | 0.6 | 0.7 | Right leg |
|  |  | 2 | 2.9 | 3.2 | Right leg |
| 2 | Unknown | 1 | 6.7 | 11.3 | Left leg |
| 3 | 5 | 1 | 10.9 | 10.9 | Right leg |
| 4 | 2 | 1 | 0.7 | 0.9 | Left leg |
|  |  | 2 | 1.3 | 1.1 | Left leg |
| 5 | >20 | 1 | 3.1 | 2.8 | Left leg |
| 6 | >10 | 1 | 30* | 30* | Right leg |

\*The total wound area exceeded 30 cm². In accordance with the protocol, treatment was limited to a 30 cm² area in the proximal part of the wound, just below the knee, and this treated area is the value reported. As the wound healed and its borders changed, the treatment area was adjusted so that it remained 30 cm² throughout the study.
<sup>†</sup>Time since the participant's first leg ulcer diagnosis, not the duration of the current target ulcer.

### 3.3 Primary endpoints

#### Adverse events

No deaths, SAEs, other significant AEs, or withdrawals due to AEs were recorded during the study. Three of 6 participants reported a total of 7 AEs (Supplementary Tables 4 and 5). Each type of AE (preferred term) was reported by only 1 participant. All AEs were assessed as unlikely to be related to the TCP-25 treatment, and all were considered mild (2 events) or moderate (5 events) in intensity.

Participant 6 had a wound-associated AE: an infection of moderate intensity (MedDRA preferred term: skin infection) that arose on Day 26, the day of the last TCP-25 application (18 days after initiation of TCP-25 treatment). The infection occurred in an area of the large wound, outside the proximal 30 cm² area treated with TCP-25. It was treated with clindamycin and ciprofloxacin according to clinical routine and was assessed by the investigator as unlikely to be related to the TCP-25 treatment. Other moderate-intensity AEs included extremity pain, toothache, diarrhea, and elevated C-reactive protein. The 2 mild AEs were dysphagia and increased blood creatinine.

#### Local tolerability

The investigator observed no abnormal local reactions (erythema, edema and swelling, necrosis, crusting, or hemorrhage) in any TCP-25-treated wound area at any visit, relative to expected wound healing.

#### Safety measurements

There were no clinically relevant changes in mean ECG parameters (heart rate, PR interval, QRS duration, QT interval, or QTcF) between baseline (Day 8) and Day 29 and no indication of dose-dependent effects on safety parameters. Similarly, we did not observe any clinically relevant changes in mean vital sign parameters (systolic and diastolic blood pressure, pulse rate, or weight) between baseline (Day 8) and Day 29, and no dose-dependent effects. No participant had any abnormal ECG or vital signs that were deemed to be clinically significant by the investigator.

Mean laboratory parameters (clinical chemistry, hematology, or coagulation) did not undergo any clinically relevant changes between baseline (Day 8) and Day 26, and no dose-dependent effects on laboratory parameters were observed. All participants had at least 1 out-of-range clinical chemistry, hematology, or coagulation value at 1 or more visits. Two participants had clinically significant laboratory abnormalities reported as AEs: one had increased C-reactive protein (CRP) during the 2.9 mg/mL treatment period, and the other had increased blood creatinine during follow-up. Both were judged unlikely to be related to the study treatment.

### 3.4 Secondary endpoint

No quantifiable plasma TCP-25 concentrations were observed in any sample from the six participants after repeated dosing at 2.9 and 8.6 mg/mL (lower limit of quantification: 90 nmol/L), suggesting no or negligible systemic uptake from treated wounds.

### 3.5 Exploratory endpoints

Participant 6 was excluded from the exploratory analyses (n = 5) because their wound remained larger than the 30 cm² area treated per protocol, so wound area measurements were not comparable with those of other participants. Individual wound area trajectories are shown in Figure 3A. During the standard of care run-in period (Days 1-8), wound area increased in participants 1 and 2 (by 11% and 69%), was unchanged in participants 3 and 4, and decreased by 10% in participant 5. During TCP-25 treatment (Days 8-29), wound area decreased by day 29 in all 5 participants, with the largest reductions in participants 2, 3, and 4 (50%, 37%, and 100%). Participant 4 achieved complete closure of both target wounds by Day 26, and the wounds remained closed at the end-of-study visit.

**Figure 3.**
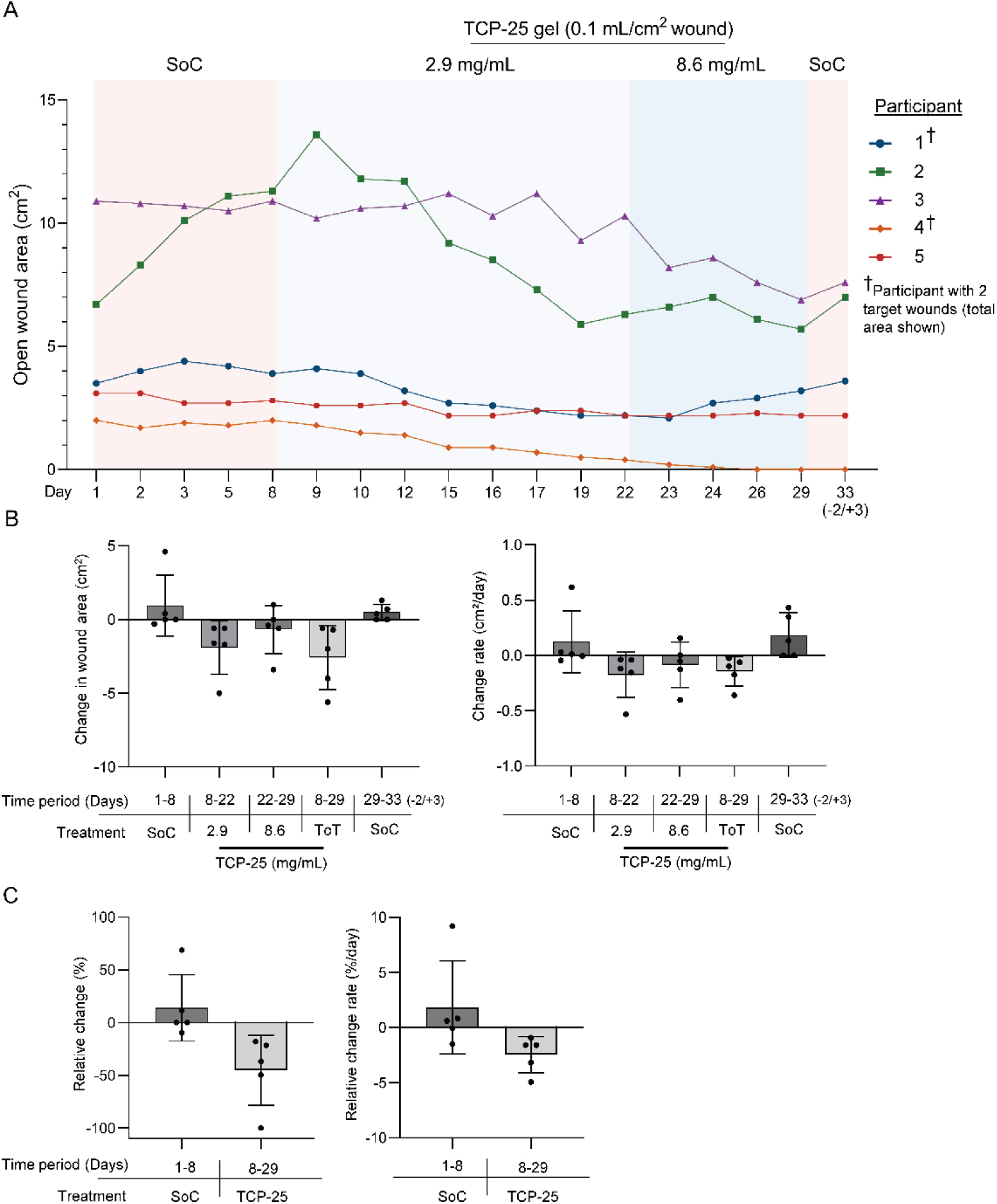
Exploratory analysis of wound healing. All exploratory analyses included n = 5 participants; participant 6 was excluded because their wound exceeded 30 cm² and was treated over a fixed 30 cm² area per protocol, making their data not directly comparable. For participants with two target wounds (^†^), the summed wound area was used. Negative values indicate a decrease in wound area. (A) Individual wound area trajectories. Background shading indicates the treatment periods. Day 33 (-2/+3) denotes the end-of-study visit window. (B) Change in wound area (left) and change rate (right) for each study period. (C) Relative change (left) and relative change rate (right) for the run-in and total TCP-25 treatment periods. In B-C, bars show the mean and error bars the SD, with individual values overlaid. Change rates are slopes from linear regression of all wound area measurements within each period. SoC, standard of care; ToT, total TCP-25 treatment period.

During the run-in period, the mean change in wound area was +0.94 cm² (SD 2.06), and the mean relative change was +14.1% (SD 31.4) (Figure 3B-C). During the total TCP-25 treatment period, the mean change was -2.58 cm² (SD 2.18), and the mean relative change was -45.1% (SD 33.2). The mean rates of change were +0.12 cm²/day (SD 0.28) and +1.8%/day (SD 4.2) during run-in, and -0.14 cm²/day (SD 0.13) and -2.4%/day (SD 1.6) during TCP-25 treatment. During follow-up (Days 29-33), the mean change in wound area was +0.48 cm² (SD 0.54), corresponding to +0.18 cm²/day (SD 0.20).

## 4 Discussion

Repeated topical application of TCP-25 gel was well tolerated over three weeks in six patients with hard-to-heal leg ulcers. All participants completed the study, and no serious adverse events or abnormal local reactions were reported. Seven adverse events occurred in three participants, including one wound-associated skin infection. All events were mild or moderate and assessed by the investigator as unlikely to be related to treatment. No treatment-related safety concerns were identified in the ECG, vital signs, or laboratory assessments. No concentration of TCP-25 was quantifiable in plasma above the limit of quantification after repeated application. These observations extend the safety and tolerability findings previously reported in healthy volunteers with experimental suction blister wounds (31) to older patients with larger hard-to-heal leg ulcers and comorbidities.

Although not designed or powered to assess efficacy, this study showed an encouraging pattern in the exploratory wound assessments. Mean wound area increased slightly during the one-week standard care run-in, whereas all five participants included in the exploratory analysis showed reductions in wound area during TCP-25 treatment, and one participant achieved complete wound closure. Preclinical studies have shown that TCP-25 can reduce inflammatory responses and bacterial burden in experimental wound models (21,30). Such effects could be relevant to hard-to-heal venous leg ulcers, in which elevated inflammatory mediators and persistent stimulation of innate immune responses have been associated with poor healing (11,37). However, the short run-in and absence of a placebo or other concurrent control group mean that any additional benefit of TCP-25 over standard care remains uncertain. Larger randomized, blinded, placebo-controlled studies are needed to determine whether TCP-25 improves healing when added to standard care.

Several limitations of this study should be acknowledged. The small sample size (n = 6) limits the ability to detect uncommon adverse events. The three-week treatment period and brief follow-up limited the assessment of delayed adverse effects and sustained wound healing. The open-label design may introduce bias in adverse event reporting and investigator assessments, including wound area measurements. Variation in baseline wound size may have influenced healing responses, and differences in treated area resulted in different total amounts of TCP-25 applied. Recruitment at a single center and inclusion of only older white European participants also limit generalizability.

This study, Part 2 of a 3-part Phase 1 clinical trial, demonstrates that topical TCP-25 gel was well tolerated after repeated application over three weeks in six patients with hard-to-heal leg ulcers. Together with the favorable safety findings from Part 3 in patients with dystrophic epidermolysis bullosa (38), these results support continued clinical development of TCP-25 for hard-to-heal wounds.

## Acknowledgments

We acknowledge AdvanSci Research Solutions AB for medical writing services. We thank Susanne Erdmann, Anne Nielsen, Kerstin Persson, and other personnel at the Department of Dermatology in Lund, as well as Åsa Håkansson, Kerstin Weber, and other personnel at the Clinical Trial Unit at Skane University Hospital in Lund for their support. We also thank Ann-Charlotte Strömdahl, José Cardoso, and the BMC team for expert technical assistance. We acknowledge Caroline Hammarström (project leader) and Isabelle Rudolfsson (monitor) at Clinical Trial Consultants AB for project management support.

## Author Contributions

The following authors contributed to each of the following roles (defined according to the CRediT taxonomy): Conceptualization and design of methodology, KW, SE, KL, MH, AKL, MH, and AS; formal analysis (statistics), KW; investigation (performing experiments and data collection) and validation, KW, SE, KL; resources (provision of patients and samples), KW, SE, KL, AS; data curation, KW, SE, KL; writing (original draft preparation) KW and AS; writing (review and editing), KW, SE, KL, MH, AKL, MH, and AS; visualization, KW; supervision, KL and AS; project administration, KW and AS; funding acquisition, AS. All authors have read and agreed to the published version of the manuscript.

## Data availability statement

De-identified data supporting the exploratory wound area analyses are provided in the Supplementary Data file. Other data supporting the findings of this study are available from the corresponding author upon reasonable request. Certain data availability is subject to privacy restrictions to protect the participants’ privacy.

## Ethics declarations & trial registry information

This study was conducted in accordance with a predefined protocol and adhered to the International Council for Harmonization E6 Good Clinical Practice guideline, the Declaration of Helsinki, European Union Clinical Trials Directive 2001/20/EC. The study protocol was approved by the Swedish Medical Products Agency (Läkemedelsverket, EudraCT Number: 2021-004728-14) and the Swedish Ethical Review Authority (Etikprövningsmyndigheten, application number 2022-00527-1, amendment number 2023–05051-02). This study represents Part 2 of a three-part Phase I clinical trial with ClinicalTrials.gov identifier: NCT05378997, first registered on 25 April 2022. All participants provided written informed consent prior to participation.

## Supporting information

*Table of contents for file “Supplementary Material.docx”*

Inclusion and exclusion criteria

General study restrictions

Study withdrawal

Dose escalation and stopping criteria

Supplementary Table 1

Safety assessment procedures

Definition of causality of adverse events

Medical history

Supplementary Table 2

Concomitant medication

Supplementary Table 3

Adverse events

Supplementary Table 4

Supplementary Table 5

*Table of contents for file “Supplementary Data.xlsx”*

All exploratory wound area measurements

