## Supplementary material for "Results of an open-label, single-arm, phase I study evaluating the safety, tolerability, and pharmacokinetics of topical TCP-25 in patients with hard-to-heal leg ulcers"

#### Contents



- Inclusion and exclusion criteria ... 2
- General study restrictions ... 3
- Study withdrawal ... 4
- Dose escalation and stopping criteria ... 5
  - Supplementary Table 1 ... 5
- Safety assessment procedures ... 6
- Definition of causality of adverse events ... 6
- Medical history ... 7
  - Supplementary Table 2 ... 7
- Concomitant medication ... 9
  - Supplementary Table 3 ... 9
- Adverse events ... 11
  - Supplementary Table 4 ... 11
  - Supplementary Table 5 ... 12

### Inclusion and exclusion criteria

#### <u>Inclusion criteria:</u>

1) Willing and able to give written informed consent for participation in the study.
2) Male patient, or female patient of non-childbearing potential, ≥40 years of age at the time of signing the informed consent.
3) Male subjects had to be willing to use condom or be vasectomised or practice sexual abstinence to prevent pregnancy and drug exposure of a partner and refrain from donating sperm from the date of the last dosing until 3 months after the last dosing with the IMP. Their female partner of childbearing potential had to use contraceptive methods with a failure rate of < 1% to prevent pregnancy.
   Women of non-childbearing potential were defined as pre-menopausal females who were sterilised (tubal ligation or permanent bilateral occlusion of fallopian tubes); or females who had undergone hysterectomy or bilateral oophorectomy; or post-menopausal defined as 12 months of amenorrhea (in questionable cases a blood sample with detection of FSH 25-140 IU/L was confirmatory).
4) Clinically relevant medical history, vital signs, ECG, and laboratory values at the time of screening, as judged by the Investigator.
5) Patients diagnosed with venous insufficiency by relevant physiological tests including Doppler or venous plethysmography or diagnosed by relevant clinical evaluations.
6) Systolic index > 0.6 (Data from medical records from the last 2 years, or the assessment had to be repeated at the screening visit).
7) Ulcer duration > 6 weeks
8) Total target ulcer area applicable for treatment: $\leq 30\ cm^2$ (as measured with the Silhouette imaging equipment at the screening visit). (The target ulcer area could not consist of >2 separate ulcers.)
9) Ability to tolerate compression bandaging.
10) Willing to attend study site visits.

#### <u>Exclusion criteria:</u>

1) Presence or documented illness, which in the Investigator’s opinion could negatively affect wound healing or interfere with the study conduct.

2) Target wound present for more than 5 years.
3) Clinical signs of infection in or around the wound in need of antibiotic treatment.
4) Albumin <25 g/L or capillary haemoglobin (Hb) <90 g/L, or haemoglobin A1c (HbA1c) > 70 mmol/mol at the time of the screening visit.
5) Any planned major surgery within the duration of the study.
6) Patients receiving or had received the following treatments within 2 weeks prior to screening:
   a) systemic corticosteroids above 5 mg prednisolone or equivalent, or
   b) immunosuppressant agents; or
   c) antibiotics via any route.
7) Regular use of anticoagulants (*i.e.,* heparin, warfarin, coumarins, other anticoagulants affecting activated partial thromboplastin time [APTT] and/or prothrombin complex/international normalised ratio [PK/INR] per Investigator’s judgement) within 2 weeks prior to the first administration of IMP, at the discretion of the Investigator.
8) History of severe allergy/hypersensitivity or ongoing allergy/hypersensitivity, as judged by the Investigator, or history of hypersensitivity to drugs with a similar chemical structure or class to TCP-25 or to any excipients of the hydrogel.
9) Planned treatment or treatment with another investigational drug within 3 months prior to Day -1.
10) Plasma donation within 1 month of screening or blood donation (or corresponding blood loss) during the 3 months prior to screening.
11) Involvement in the planning and/or conduct of the study.
12) Investigator considers the patient unlikely to comply with study procedures, general restrictions (listed below), and requirements.

#### General study restrictions

1) Contraception Requirements: The male patients are expected to use condom to prevent pregnancy and drug exposure of a partner and refrain from donating sperm from the date of dosing until 4 weeks after the last dosing of the IMP.

2) Nicotine: Smoking (>3 cigarettes per day) or use of nicotine-containing products is not allowed from screening to the end-of-study visit.

3) Blood donation: The patients must not donate blood or plasma during the study until 3 months after the final medical examination at the end-of-study visit.

4) Participation in other clinical studies: Study patients are not allowed to participate in any other interventional clinical study during the study period.

#### Study withdrawal

Participants were free to discontinue study participation at any time without affecting their right to appropriate follow-up investigation or future care. When possible, the reason for withdrawal of consent was documented.

Participants could be discontinued from the study at any time at the investigator's discretion for the following reasons:

- Participant decision to withdraw
- Severe non-compliance with study protocol procedures, as determined by the investigator and/or sponsor
- Loss to follow-up
- Significant adverse events posing risk to the participant, as determined by the investigator and/or sponsor
- Withdrawal of informed consent for use of biological samples
- Pregnancy
- Death
- Development of exclusion criteria during the study that, in the investigator's opinion, posed risk to the participant
- Use of prohibited medication

Participants who prematurely discontinued study participation were questioned regarding reason(s) for discontinuation and presence of any adverse events. When participants withdrew consent, investigators asked whether they were willing to undergo end-of-study visit procedures as soon as possible. Ongoing adverse events were followed according to standard procedures. The primary reason for discontinuation or early withdrawal was documented for each case.

### Dose escalation and stopping criteria

*Supplementary Table 1*: Dose escalation and termination rules for individual and dose group level

| **Stop criterion** | **Action taken** |
| --- | --- |
| No subjects with serious adverse events (SAE) considered at least possibly related to administration of investigational medicinal product (IMP) i.e. a serious adverse reaction (SAR) | Escalate to the next higher dose level |
| If 1 subject on active treatment has an SAE assessed as at least possibly related to administration of IMP | 1. Stop dosing of subject with potential SAR, withdrawal of subject.<br>2. Evaluation by iSRC and recommendation to sponsor.<br>3. Sponsor decision how to proceed:<br>• Subject meets stop criterion-stop further dosing at this dose level for all subjects<br>• Sponsor decides if the study will be terminated or if dosing will commence at a lower dose level or at an intermediate dose level |
| **Final dosing stop and termination of study** | |
| If 2 participants on active treatment in different cohorts have SAEs assessed as at least possibly related to administration of IMP | 1. Stop dosing of subjects with potential SAR, withdrawal of subjects.<br>2. Evaluation by iSRC and recommendation to sponsor.<br>3. Subjects meet stop criterion: Termination of study. |

Adapted from the clinical study protocol, which covered all three parts of the trial. Unblinding steps, which applied only to the blinded Part 1, were omitted. iSRC, internal safety review committee.

#### Safety assessment procedures

Single 12-lead electrocardiograms (ECGs) were recorded with participants supine after 10 minutes of rest. Measurements included heart rate, PR interval, QRS duration, QT interval, and QT corrected using Fridericia’s formula (QTcF). Systolic and diastolic blood pressure and pulse were measured with participants seated after 10 minutes of rest.

Clinical chemistry included alanine aminotransferase (ALT), aspartate aminotransferase (AST), creatinine, C-reactive protein (CRP), and glycated hemoglobin (HbA1c). Hematology included hematocrit, hemoglobin, total leukocyte count and differential, platelets, mean corpuscular volume (MCV), and mean corpuscular hemoglobin (MCH). Coagulation tests included activated partial thromboplastin time (APTT) and prothrombin complex/international normalized ratio (PK/INR). Blood samples were collected by venipuncture or through an indwelling venous catheter and analyzed using routine methods.

ECG and vital sign abnormalities and out-of-range laboratory values were assessed by the investigator for clinical significance. Clinically significant abnormalities, infections, and unexpected excessive hemorrhage were reported as adverse events (AEs). Coagulated blood in wounds was not considered an AE. Clinically significant laboratory abnormalities were reported as AEs.

#### Definition of causality of adverse events

The causal relationship with the treatment was defined as follows:

| | |
| --- | --- |
| **Probable** | The event has a strong temporal relationship to the TCP-25 gel/procedure or recurs on re-challenge, and another etiology is unlikely or significantly less likely. |
| **Possible** | The event has a suggestive temporal relationship to the TCP-25 gel/procedure, and an alternative etiology is equally or less likely. |
| **Unlikely** | The event has no temporal relationship to the TCP-25 gel/procedure or is due to underlying/concurrent illness or effect of another drug (that is, there is no causal relationship between the TCP-25 gel/procedure and the event). |

### Medical history

*Supplementary Table 2*: Medical history by system organ class and preferred term according to Medical Dictionary for Regulatory Activities (MedDRA).

| | Total<br>(N=6) | |
|---|---|---|
| System organ class<br>Preferred term | n (%) | m |
| **Total** | **6 (100%)** | **53** |
| **Skin and subcutaneous tissue disorders** | **6 (100%)** | **9** |
| Eczema | 1 (17%) | 1 |
| Skin irritation | 2 (33%) | 2 |
| Skin ulcer[†] | 5 (83%) | 5 |
| Stasis dermatitis | 1 (17%) | 1 |
| **Vascular disorders** | **5 (83%)** | **10** |
| Arterial insufficiency | 1 (17%) | 1 |
| Arteriosclerosis | 1 (17%) | 1 |
| Deep vein thrombosis | 3 (50%) | 3 |
| Hypertension | 3 (50%) | 3 |
| Peripheral venous disease | 2 (33%) | 2 |
| **Metabolism and nutrition disorders** | **4 (67%)** | **4** |
| Hypokalaemia | 1 (17%) | 1 |
| Type 1 diabetes mellitus | 1 (17%) | 1 |
| Type 2 diabetes mellitus | 1 (17%) | 1 |
| Vitamin C deficiency | 1 (17%) | 1 |
| **General disorders and administration site conditions** | **3 (50%)** | **4** |
| Oedema | 1 (17%) | 1 |
| Pain | 1 (17%) | 1 |
| Peripheral swelling | 2 (33%) | 2 |
| **Musculoskeletal and connective tissue disorders** | **3 (50%)** | **4** |
| Arthritis | 1 (17%) | 1 |
| Muscle spasms | 1 (17%) | 1 |
| Pain in extremity | 2 (33%) | 2 |
| **Cardiac disorders** | **2 (33%)** | **3** |
| Atrial fibrillation | 2 (33%) | 2 |
| Cardiac failure | 1 (17%) | 1 |

| | Total<br>(N=6) | |
|---|---|---|
| System organ class<br>Preferred term | n (%) | m |
| **Gastrointestinal disorders** | **2 (33%)** | **2** |
| Constipation | 1 (17%) | 1 |
| Diarrhoea | 1 (17%) | 1 |
| **Infections and infestations** | **2 (33%)** | **2** |
| Diverticulitis | 1 (17%) | 1 |
| Skin infection | 1 (17%) | 1 |
| **Psychiatric disorders** | **2 (33%)** | **2** |
| Anxiety | 1 (17%) | 1 |
| Insomnia | 1 (17%) | 1 |
| **Respiratory, thoracic, and mediastinal disorders** | **2 (33%)** | **4** |
| Epistaxis | 2 (33%) | 2 |
| Pulmonary embolism | 1 (17%) | 1 |
| Rhinorrhoea | 1 (17%) | 1 |
| **Blood and lymphatic system disorders** | **1 (17%)** | **1** |
| Iron deficiency anaemia | 1 (17%) | 1 |
| **Congenital, familial, and genetic disorders** | **1 (17%)** | **1** |
| Klinefelter's syndrome | 1 (17%) | 1 |
| **Immune system disorders** | **1 (17%)** | **1** |
| Seasonal allergy | 1 (17%) | 1 |
| **Injury, poisoning and procedural complications** | **1 (17%)** | **2** |
| Lower limb fracture | 1 (17%) | 1 |
| Wound complication | 1 (17%) | 1 |
| **Neoplasms benign, malignant, and unspecified (incl cysts and polyps)** | **1 (17%)** | **1** |
| Myelodysplastic syndrome | 1 (17%) | 1 |
| **Nervous system disorders** | **1 (17%)** | **3** |
| Cerebrovascular accident | 1 (17%) | 1 |
| Hemiparesis | 1 (17%) | 1 |
| Neuralgia | 1 (17%) | 1 |

n: number of subjects. m: number of events.

[†]: All 6 participants had skin ulcers. One case, documented in medical records and confirmed by the investigator, was inadvertently omitted from the medical history log.

### Concomitant medication

*Supplementary Table 3*: Concomitant medications by WHODrug preferred name.

| | Total (N=6) | |
| --- | --- | --- |
| Preferred name | n (%) | m |
| **Total** | **6 (100%)** | **75** |
| Acetylsalicylic acid | 1 (17%) | 1 |
| Amitriptyline | 1 (17%) | 1 |
| Amlodipine | 1 (17%) | 1 |
| Ascorbic acid | 1 (17%) | 1 |
| Atorvastatin | 1 (17%) | 1 |
| Atorvastatin calcium | 1 (17%) | 1 |
| Bendroflumethiazide | 1 (17%) | 1 |
| Candesartan | 1 (17%) | 1 |
| Ciprofloxacin | 1 (17%) | 1 |
| Clindamycin hydrochloride | 1 (17%) | 1 |
| Codeine phosphate hemihydrate;Paracetamol | 1 (17%) | 1 |
| Dabigatran Etexilate Mesilate | 1 (17%) | 1 |
| Desloratadine | 1 (17%) | 1 |
| Econazole nitrate;Triamcinolone acetonide | 4 (67%) | 4 |
| Felodipine | 1 (17%) | 1 |
| Ferric derisomaltose | 1 (17%) | 1 |
| Flucloxacillin sodium | 1 (17%) | 1 |
| Furosemide | 3 (50%) | 3 |
| Hydrochlorothiazide;Losartan | 1 (17%) | 1 |
| Ibuprofen | 1 (17%) | 1 |
| Insulin degludec | 1 (17%) | 1 |
| Insulin human | 1 (17%) | 1 |
| Insulin human injection, isophane | 1 (17%) | 1 |
| Lactobacillus nos | 1 (17%) | 1 |
| Lidocaine hydrochloride | 2 (33%) | 2 |
| Linagliptin | 1 (17%) | 1 |
| Macrogol 3350;Potassium chloride;Sodium bicarbonate;Sodium chloride | 2 (33%) | 2 |

| | Total (N=6) | |
| --- | --- | --- |
| Preferred name | n (%) | m |
| Magnesium | 1 (17%) | 1 |
| Metoprolol | 1 (17%) | 1 |
| Mometasone furoate | 6 (100%) | 7 |
| Other antiseptics and disinfectants | 1 (17%) | 1 |
| Oxazepam | 1 (17%) | 1 |
| Oxycodone | 3 (50%) | 3 |
| Oxycodone hydrochloride | 2 (33%) | 2 |
| Paracetamol | 5 (83%) | 5 |
| Potassium chloride | 1 (17%) | 1 |
| Potassium permanganate | 4 (67%) | 4 |
| Ramipril | 2 (33%) | 2 |
| Red blood cells | 1 (17%) | 1 |
| Rivaroxaban | 2 (33%) | 2 |
| Spironolactone | 1 (17%) | 1 |
| Tapentadol Hydrochloride | 1 (17%) | 2 |
| Urea | 3 (50%) | 3 |
| Zinc oxide | 3 (50%) | 3 |
| Zopiclone | 1 (17%) | 1 |

n: number of subjects. m: number of events.

### Adverse events

*Supplementary Table 4**:*** Overview of adverse events

| | Treatment period 1-2 TCP-25 2.9 mg/mL (N=6) | | Treatment period 3 TCP-25 8.6 mg/mL (N=6) | | Follow-up (N=6) | | Total (N=6) | |
| --- | --- | --- | --- | --- | --- | --- | --- | --- |
| | n (%) | m | n (%) | m | n (%) | m | n (%) | m |
| **Any AE** | 3 (50%) | 5 | 1 (17%) | 1 | 1 (17%) | 1 | 3 (50%) | 7 |
| **Any SAE** | 0 | 0 | 0 | 0 | 0 | 0 | 0 | 0 |
| **Any AE leading to withdrawal from study** | 0 | 0 | 0 | 0 | 0 | 0 | 0 | 0 |
| **Any AE leading to death** | 0 | 0 | 0 | 0 | 0 | 0 | 0 | 0 |
| **Causality** | | | | | | | | |
| Unlikely Related | 3 (50%) | 5 | 1 (17%) | 1 | 1 (17%) | 1 | 3 (50%) | 7 |
| Possibly Related | 0 | 0 | 0 | 0 | 0 | 0 | 0 | 0 |
| Probably Related | 0 | 0 | 0 | 0 | 0 | 0 | 0 | 0 |
| **Severity** | | | | | | | | |
| Mild | 1 (17%) | 1 | 0 | 0 | 1 (17%) | 1 | 2 (33%) | 2 |
| Moderate | 3 (50%) | 4 | 1 (17%) | 1 | 0 | 0 | 3 (50%) | 5 |
| Severe | 0 | 0 | 0 | 0 | 0 | 0 | 0 | 0 |
| Life-Threatening | 0 | 0 | 0 | 0 | 0 | 0 | 0 | 0 |
| Death | 0 | 0 | 0 | 0 | 0 | 0 | 0 | 0 |

N: number of patients in treatment group. Percentages are based on N. n: number of patients. M: number of events.

*Supplementary Table 5**:*** Adverse events by system organ class and preferred term

| | Treatment period 1-2 TCP-25 2.9 mg/mL (N=6) | | Treatment period 3 TCP-25 8.6 mg/mL (N=6) | | Follow-up (N=6) | | Total (N=6) | |
|---|---|---|---|---|---|---|---|---|
| System organ class<br>Preferred term | n (%) | m | n (%) | m | n (%) | m | n (%) | m |
| **Total** | **3 (50%)** | **5** | **1 (17%)** | **1** | **1 (17%)** | **1** | **3 (50%)** | **7** |
| **Gastrointestinal disorders** | **2 (33%)** | **3** | **0** | **0** | **0** | **0** | **2 (33%)** | **3** |
| Diarrhoea | 1 (17%) | 1 | 0 | 0 | 0 | 0 | 1 (17%) | 1 |
| Dysphagia | 1 (17%) | 1 | 0 | 0 | 0 | 0 | 1 (17%) | 1 |
| Toothache | 1 (17%) | 1 | 0 | 0 | 0 | 0 | 1 (17%) | 1 |
| **Investigations** | **1 (17%)** | **1** | **0** | **0** | **1 (17%)** | **1** | **2 (33%)** | **2** |
| Blood creatinine increased | 0 | 0 | 0 | 0 | 1 (17%) | 1 | 1 (17%) | 1 |
| C-reactive protein increased | 1 (17%) | 1 | 0 | 0 | 0 | 0 | 1 (17%) | 1 |
| **Infections and infestations** | **0** | **0** | **1 (17%)** | **1** | **0** | **0** | **1 (17%)** | **1** |
| Skin infection | 0 | 0 | 1 (17%) | 1 | 0 | 0 | 1 (17%) | 1 |
| **Musculoskeletal and connective tissue disorders** | **1 (17%)** | **1** | **0** | **0** | **0** | **0** | **1 (17%)** | **1** |
| Pain in extremity | 1 (17%) | 1 | 0 | 0 | 0 | 0 | 1 (17%) | 1 |

N: number of patients in treatment group. Percentages are based on N. n: number of patients. M: number of events.
